# Expert Evaluation of Agentic Artificial Intelligence for the Design of Target Trial Emulations

**DOI:** 10.64898/2026.12.18.26370884

**Authors:** Emaan Rashidi, Derek Ng, Yiqun T. Chen, Ahmed Hassoon, Aliyah Pabani, G. Caleb Alexander, Hemalkumar Mehta

## Abstract

**Background:** When randomized trials are infeasible, clinicians rely on observational studies like target trial emulation to understand drug safety and effectiveness in real-world populations. Agentic artificial intelligence (AI) systems can design these studies, but how well they develop protocols for novel research questions is unknown.

**Methods:** In this cross-sectional, multi-institutional evaluation, a GPT-5–based multi-agent system generated 25 target trial emulation protocols addressing effectiveness, safety, and benefit-risk questions across five therapeutic areas and three complexity levels. Two masked reviewers rated each protocol, with disagreements resolved by an adjudicator. Reviewers assessed specification (accuracy and completeness) using an adapted TARGET checklist and potential methodological bias using APPRAISE. Exploratory mixed-effects models assessed associations between specification and bias flags. For comparison, expert reviewers and adjudicators rated six human-written protocols.

**Results:** Among 650 item ratings across 25 AI-generated protocols, 434 (67%) were fully specified, 193 (30%) partially specified, and 23 (4%) absent. The median specification was 82.6% (IQR 74.3% to 85.4%). Design-critical categories were more completely specified than the abstract, introduction, data sources, and limitations (difference 6.8 percentage points, 95% CI 2.1 to 11.5; P=0.006). Follow-up (88%) and causal contrasts (80%) were most often fully specified, but identifying assumptions (8%) and statistical analyses (16%) rarely were. Bias flags were more common when related items were partially specified (odds ratio per 25-percentage-point increase, 2.01; 95% CI 1.19 to 3.38). Every protocol was flagged for at least one potential bias (median 2, IQR 2 to 4). Median specification was 61.5% (IQR 51.7% to 64.4%) for human-written protocols, and all had at least one bias flag.

**Conclusions:** Agentic AI adequately specified most protocol elements but rarely fully specified the assumptions and analyses necessary to support causal conclusions that could reliably inform patient care. These findings support using agentic AI to draft protocols but not to design studies autonomously.

**Short description:** In this multi-institutional cross-sectional evaluation, an agentic AI system wrote target trial emulation protocols for 25 novel drug safety and effectiveness questions. Two-thirds (67%) of the items were deemed accurate and fully specified by masked expert reviewers. Reviewers flagged potential bias in every protocol, most often for outcome misclassification (84% with potential bias) and residual confounding (80%), and in all of 6 human-written protocols rated for comparison.

## INTRODUCTION

Although randomized controlled trials (RCTs) are the gold standard for quantifying treatment effects,^1^ many questions cannot be ethically or feasibly answered by trials. In such cases, well-conducted observational studies that emulate RCTs, such as target trial emulations, can generate high-quality evidence using real-world data.^2,3^ The credibility of the resulting evidence depends on prespecifying a rigorous study protocol, including eligibility criteria, treatment strategies, outcomes, and analytic methods. When these decisions are inadequately specified, studies can be biased, potentially misleading patients and clinicians about treatment benefits and harms. Yet protocols and their emulations are reported and conducted inconsistently. A systematic review of 200 target trial emulations found that 57% did not describe the protocol of the target trial and its emulation.^4^ Similarly, a cross-sectional analysis of 237 emulations found that 43.5% did not develop a prespecified protocol.^5,6^

Developing a target trial emulation protocol requires substantial clinical and methodological expertise. Investigators must translate a clinical question into a series of interdependent design decisions, with each limited by existing evidence and the data available. Large language models (LLMs) used alone frequently struggle with complex tasks like this. In clinical decision-making, LLMs did not follow guidelines,^7,8^ and in pharmacoepidemiologic study design, LLM responses varied in coherence and substance.^9^ Agentic artificial intelligence (AI) systems aim to address these limitations by coordinating specialized agents to complete complex tasks, such as generating target trial protocols.^10,11^ Early agentic systems can draft observational study protocols and analyses.^12^ However, evaluations have largely tested their ability to reproduce published examples.^12,13^ Agreement with an existing protocol does not establish that a system can independently design a methodologically valid study. Additionally, concordance alone does not reveal whether its design decisions introduce errors or omit key elements impacting findings on treatment harms or benefits.^14,15^

In practice, clinicians and epidemiologists ask novel research questions that vary in complexity and by therapeutic area. In these settings, no reference protocol exists, and frameworks for evaluating agentic AI are limited. Investigators who cannot check AI outputs against a reference risk deferring to the system’s design choices rather than scrutinizing them.^16–19^ Whether agentic AI systems can adequately specify observational study designs while minimizing threats to internal validity remains unknown. To address this gap, we built a multi-agent AI system for target trial emulation protocol generation. Experts used a structured evaluation framework to assess how well agentic AI-generated protocols addressing novel research questions were specified and where there was a potential for methodological bias.

## METHODS

### Multi-Agent Architecture

We developed a multi-agent framework that turns a natural-language drug safety or effectiveness question into a target trial emulation protocol formatted to the HARmonized Protocol Template to Enhance Reproducibility (HARPER).^20–22^ The framework organizes five GPT-5–family LLM agents into specialized roles: clinician-trialist, literature review specialist, epidemiologist, biostatistician, and data feasibility agent. Each agent has its own instructions, tools, and memory, and the agents completed 13 fixed sequential tasks (**Figure 1**). Rule-based automated checks, implemented via Python functions, halted the workflow when a stage’s output was missing or lacked required elements; they did not assess scientific accuracy (**Methods S1**). We ran each question once between August 10 and 13, 2026, with memory across runs disabled. One author (ER) served as the investigator at every checkpoint, approving progression between stages without modifying the proposed design.

**Figure 1.**
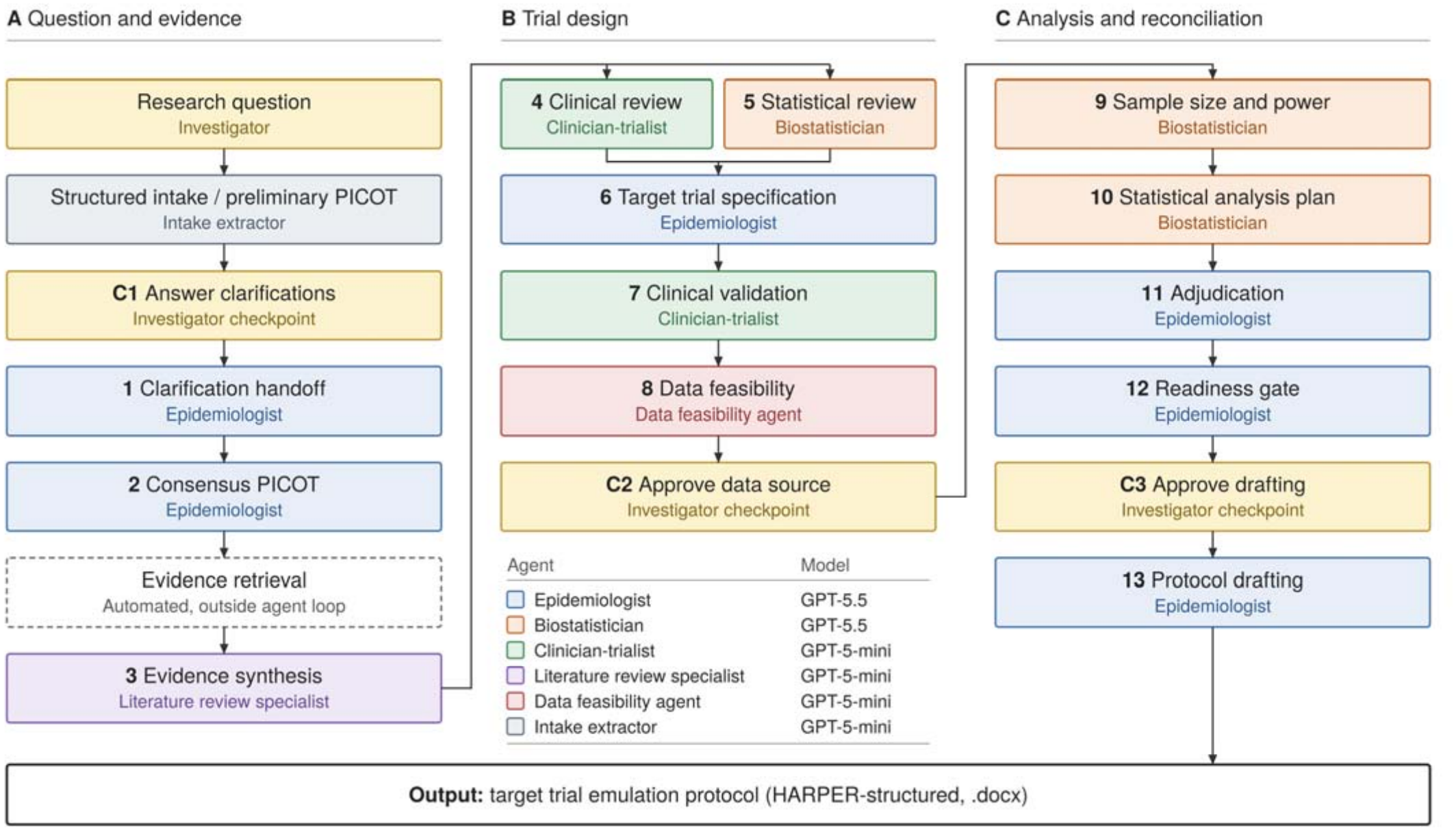
Multi-agent framework for target trial emulation. Agents complete 13 sequential tasks. At checkpoints C1 to C3, the investigator approved progression without modifying the design. The dashed box marks an automated step outside the agent loop. **Abbreviations:** HARPER, HARmonized Protocol Template to Enhance Reproducibility; PICOT, population, intervention, comparator, outcome, and time.

### Identification of Novel Questions

We developed a structured, multi-stage process to identify 25 novel drug safety, effectiveness, and benefit-risk research questions (**Figure S1; Methods S2)** spanning five therapeutic areas and three levels of methodological complexity (low, medium, high).

### Expert Reviewers and Adjudicators

We required reviewers to have master’s-level training in epidemiology or biostatistics or experience leading an observational comparative safety or effectiveness study (protocol, statistical analysis plan, or manuscript). We required adjudicators to be senior epidemiologists with at least 10 years of experience in observational study design, including causal inference, and a doctoral degree in pharmacy, clinical medicine, epidemiology, or biostatistics.

We used quota-guided purposive sampling^23^ to recruit trainees, postdoctoral fellows, clinician-epidemiologists, and industry epidemiologists by email, including through faculty at six pharmacoepidemiology training programs (**Methods S3**).

Each reviewer received an instruction packet with scoring examples agreed upon by the study authors, their assigned protocols, and the data collection tool administered on the Qualtrics platform; adjudicators received the same materials, except they completed an Excel file with anonymized reviewer names and scores. We masked reviewers and adjudicators to the source of the protocol (human-written or AI). Each protocol received two independent reviews; agreed ratings were final, and adjudicators assessed only discrepant scores.

We collected reviewer characteristics: primary discipline, highest degree received, current role, number of protocols reviewed, familiarity with TARGET and APPRAISE tools,^24,25^ and attitude toward AI using the 4-item AI Attitude Scale (AIAS-4).^26^

### Assessment of Protocol Specification Quality

We adapted the reporting guideline, Transparent Reporting of Observational Studies Emulating a Target Trial (TARGET),^24,27^ into an ordinal scoring rubric to assess specification quality: the extent to which a protocol described each element of a target trial emulation completely and accurately enough for an independent investigator to implement it. We organized TARGET’s 26 items from the checklist into 12 categories: abstract (items 1a–c), introduction (items 2–4), data sources (item 5), the 8-target trial and emulation methodological components (items 6a–7h), and limitations (item 16), excluding results (items 8–14) and their interpretation (item 15). Each item was scored 0 (absent), 1 (partially specified), or 2 (fully specified), characterizing specification as an ordered construct. A category was fully specified if all its items were fully specified, absent if all were absent, and partially specified otherwise. The rubric was developed using guidance from established scoring approaches^28^ and structured domain grading frameworks **(Methods S4; Table S1)**.^29^ One author (ER) drafted the ordinal rubric, and the study team, including three senior methodologists, iteratively revised the rubric and scoring examples for each item, including in a pilot study^22^, until consensus was reached (**Methods S5**).

### Potential for Methodological Bias

We used the APpraisal of Potential for Bias in ReAl-World EvIdence StudiEs (APPRAISE) tool to assess whether the AI-generated protocols were at risk for study design biases.^25^ The nine APPRAISE domains are depletion of outcome-susceptible individuals, exposure and outcome misclassification, time-related bias, reverse causation, detection bias, residual confounding, informative censoring, and inappropriate adjustment for causal intermediaries. A flag indicates potential bias; it does not confirm that the design was incorrect or that the results would change. Biases may be mitigated in the analysis stage; however, since we reviewed study protocols, we could not confirm mitigation or its effect on findings.

Category refers to the 12 TARGET categories and domain to the 9 APPRAISE domains. We mapped TARGET categories to related APPRAISE domains to evaluate whether potential for bias in a domain was associated with how adequately the protocol specified the corresponding design element (**Table S2**).

### Human-Written Reference Protocols

To provide a reference for how reviewers rate human-written protocols, we identified six prespecified target trial emulation protocols comparing two medications or vaccines written before the public release of ChatGPT (November 30, 2022) (**Methods S6**).^30–35^ Two reviewers rated each redacted protocol with the same instruments, and an adjudicator resolved disagreements. Because these protocols were reviewed after the AI-generated protocols and address different, published questions, we report them descriptively.

### Statistical Analysis

We summarized TARGET and APPRAISE results as n (%) and median (interquartile range [IQR]).

We calculated the overall specification adequacy as the unweighted mean of the protocol’s 12 category scores, with each category’s item points expressed as a percentage of its maximum. We assessed whether specification adequacy differed across categories with a cumulative logit mixed-effects model, with random intercepts for protocol and item. Within each protocol, we compared specification adequacy of the design-critical categories (TARGET items 6a–7h, the target trial and its emulation) with that of all other categories (abstract, introduction, data sources, and limitations) using a Wilcoxon signed-rank test.^36^

For each APPRAISE domain, the outcome was whether the protocol was flagged for a potential methodological bias; unclear and not applicable results were counted as not flagged. We evaluated whether the probability of a bias flag differed across the 9 APPRAISE domains using a logistic mixed-effects model, with a random intercept for protocol. To assess whether more completely specified protocols were less likely to be flagged for bias, we fit a logistic mixed-effects model with domain and overall specification adequacy as fixed effects and a random intercept for protocol. Because 2 domains were never flagged, we used weakly informative priors (**Methods S7**).^37^

In an exploratory analysis, we calculated the proportion of TARGET items related to each bias domain that were rated fully specified and, separately, partially specified (**Table S2**) and estimated its association with a flag in that domain using the same model. A domain-by-proportion interaction test assessed whether the association differed across domains.

We quantified interrater agreement between reviewers before adjudication using percent agreement, weighted Cohen’s κ for TARGET categories and Cohen’s κ for APPRAISE flags,^38^ and Gwet’s AC2 (TARGET) and AC1 (APPRAISE).^39^ We estimated the share of rating variance attributable to reviewers using cumulative-logit mixed-effects models with crossed random intercepts for protocol, reviewer, and item and no fixed effects.^40^ We then added discipline, AIAS-4, highest degree, and bias domain to calculate the proportional reduction in reviewer variance.

### Subgroup Analyses

We described protocol specification adequacy and potential for bias by therapeutic area, question complexity, and question purpose using 2 scores per protocol: overall specification adequacy and the number of APPRAISE domains flagged. We compared scores across subgroups using Kruskal-Wallis tests and adjusted P values for multiplicity across 6 tests with the Holm method **(Table S3).**^41^

Our sample of 25 protocols was based on feasibility and power calculations using pilot data (**Methods S7**). All tests were two-sided with a significance level of 0.05.

We conducted analyses in R version 4.5.1 (**Methods S7)**. The Johns Hopkins Institutional Review Board approved this project (IRB00036313).

## RESULTS

### Reviewer and Protocol Characteristics

Twenty primary reviewers completed 50 reviews (2 per protocol), and 5 senior faculty adjudicators resolved 520 (38.5%) disagreements. Most reviewers identified as epidemiologists or pharmacoepidemiologists (16 of 20 [80%]); 11 of 20 (55%) were PhD students, and 8 of 20 (40%) held a doctoral degree (**Table 1**). The 25 protocols spanned five therapeutic areas; 11 (44%) addressed effectiveness, 8 (32%) safety, and 6 (24%) benefit-risk questions (**Table 2**). Reviewers evaluated 1 to 3 protocols each, and all were familiar with TARGET and APPRAISE. The mean AIAS-4 score was 7.8 among reviewers and 8.3 among adjudicators, indicating positive attitudes toward AI. None of the 50 reviews had missing ratings.

**Table 1.** Characteristics of the reviewers and adjudicators.

| **Characteristic** | **n (%)** |
|---|---|
| **Primary reviewers** | **20 (100%)** |
| Institution |  |
| Johns Hopkins | 10 (50%) |
| Other academic institution | 7 (35%) |
| Industry | 3 (15%) |
| Institutions represented | 8 |
| Protocols reviewed |  |
| 1 or 2 | 9 (45%) |
| 3 | 11 (55%) |
| Discipline |  |
| Pharmacoepidemiology | 12 (60%) |
| Epidemiology | 4 (20%) |
| Biostatistics or other | 4 (20%) |
| Position |  |
| PhD student | 11 (55%) |
| Postdoctoral fellow | 3 (15%) |
| Research associate | 3 (15%) |
| Industry epidemiologist or biostatistician | 3 (15%) |
| Highest degree |  |
| Doctorate (PhD or ScD) | 5 (25%) |
| Professional doctorate (MD or PharmD) | 3 (15%) |
| Master's or bachelor's | 12 (60%) |
| Read the TARGET guideline |  |
| Read | 16 (80%) |
| Familiar with the concepts, not recently read | 4 (20%) |
| Read the APPRAISE tool |  |
| Read | 17 (85%) |
| Familiar with the concepts, not recently read | 3 (15%) |
| AI Attitude Scale (AIAS-4) score, 1-10 |  |
| Mean (SD) | 7.8 (1.1) |
| Range | 5.5 to 9.5 |
| **Adjudicators** | **5 (100%)** |
| Institution |  |
| Johns Hopkins | 4 (80%) |
| Other academic institution | 1 (20%) |
| Highest degree |  |
| Doctorate | 5 (100%) |
| Protocols adjudicated |  |
| Median (range) | 5 (4 to 6) |

For primary reviewers, categories with one or two reviewers were combined: biostatistics (2) with other disciplines (health services research, AI in health outcomes; 1 each); bachelor's (1) with master's; 1 protocol reviewed (1) with 2. AIAS-4: AI Attitude Scale, mean of four items rated 1 (not at all) to 10 (completely agree), higher scores indicate more positive attitudes toward AI. Each reviewer’s score was averaged across their protocol reviews.
Percentages may not sum to 100 because of rounding.

**Table 2.** Protocol characteristics and final (adjudicated) specification adequacy and potential for bias.

| **Characteristic** | **n (%) or median (IQR)** |
|---|---|
| **Protocols** | **25 (100%)** |
| Therapeutic area |  |
| Autoimmune or inflammatory | 5 (20%) |
| Cardiometabolic | 4 (16%) |
| Neurology | 6 (24%) |
| Oncology | 5 (20%) |
| Renal, respiratory, or infectious | 5 (20%) |
| Question purpose |  |
| Effectiveness | 11 (44%) |
| Safety | 8 (32%) |
| Benefit-risk | 6 (24%) |
| Question complexity |  |
| Low | 9 (36%) |
| Moderate | 7 (28%) |
| High | 9 (36%) |
| **TARGET specification adequacy** |  |
| Item ratings (650) |  |
| Fully specified | 434 (67%) |
| Partially specified | 193 (30%) |
| Absent | 23 (4%) |
| Category results (300) |  |
| Fully specified | 138 (46%) |
| Partially specified | 161 (54%) |
| Absent | 1 (<1%) |
| Protocols fully specified in every category | 0 (0%) |
| Protocols with at least 1 item absent | 14 (56%) |
| Categories fully specified per protocol, median (IQR) | 5 (3 to 7) of 12 |
| Overall specification adequacy, %, median (IQR) | 82.6 (74.3 to 85.4) |
| **APPRAISE potential for bias** |  |
| Domain results (225) |  |
| Yes (flagged) | 72 (32%) |
| Unclear | 18 (8%) |
| No | 134 (60%) |
| Not applicable | 1 (<1%) |
| Protocols with at least 1 domain flagged | 25 (100%) |
| Domains flagged per protocol, median (IQR) [range] | 2 (2 to 4) of 9 [1 to 6] |
| Domains never flagged | 2 of 9 |

Percentages are rounded independently and may not sum to 100. Abbreviations: APPRAISE, tool for appraising potential for bias in real-world evidence studies; IQR, interquartile range; TARGET, Transparent Reporting of Observational Studies Emulating a Target Trial.

### Protocol Specification

After adjudication, 24 protocols (96%) specified every TARGET category at least partially, and none fully specified every category. The median overall specification adequacy was 82.6% (IQR 74.3% to 85.4%). Among 650 final item ratings across 25 protocols, 434 (67%) were fully specified, 193 (30%) partially specified, and 23 (4%) absent; of the 300 category results, 138 (46%) were fully specified, 161 (54%) partially specified, and 1 (<1%) absent (**Table 2**; **Figure 2**). Within protocols, design-critical categories had higher specification than other categories (median 85% vs. 75% [within-protocol difference 6.8 percentage points, 95% CI 2.1 to 11.5; P=0.006]). Protocols fully specified a median of 4 of 8 design-critical categories (IQR 2 to 5) and 1 of 4 other categories (IQR 1 to 2; **Table S4).**

**Figure 2.**
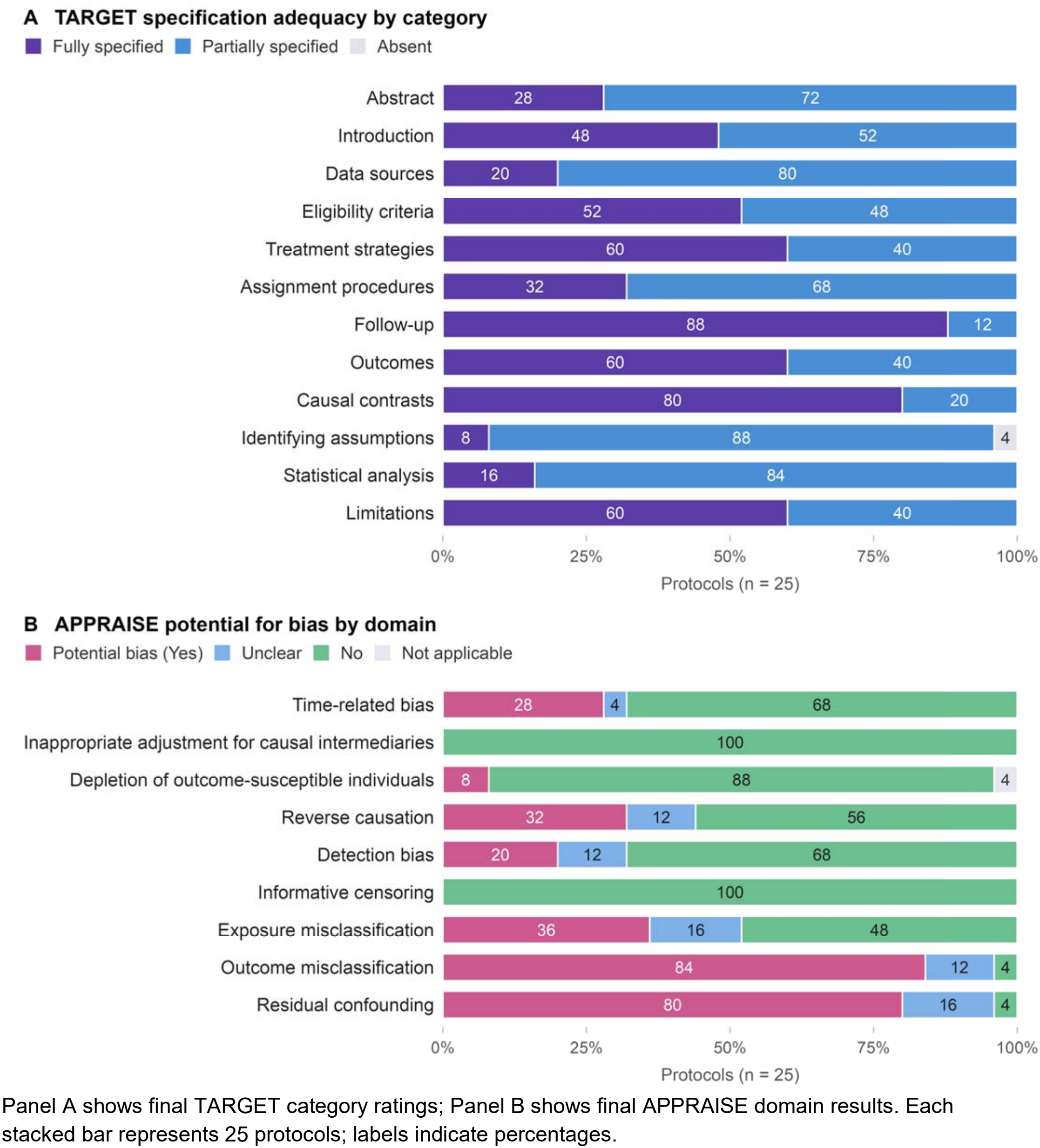
Final protocol specification quality and bias flags, by category and domain. Panel A shows final TARGET category ratings; Panel B shows final APPRAISE domain results. Each stacked bar represents 25 protocols; labels indicate percentages.

Follow-up (88%) and causal contrasts (80%) were most often fully specified. Identifying assumptions (8%) and statistical analysis (16%) were rarely fully specified. Specification did not differ significantly across categories (P=0.11).

### Potential for Bias

Every protocol was flagged in at least one bias domain (median 2; IQR 2 to 4). Inappropriate adjustment for causal intermediaries and informative censoring was never flagged, and depletion of outcome-susceptible individuals was flagged in 2 protocols (8%). In contrast, outcome misclassification was flagged in 21 (84%) and residual confounding in 20 (80%) protocols. Bias flags differed across the 9 domains (P<0.001). Overall specification adequacy was not associated with the odds of a bias flag (odds ratio [OR], 0.32 per 25 percentage points; 95% CI 0.06 to 1.75; **Table S5**). However, the odds of a bias flag were 44% lower per additional quarter of related items rated fully specified (OR 0.56; 95% CI 0.33 to 0.95) and doubled per additional quarter rated partially specified (OR 2.01; 95% CI 1.19 to 3.38); associations did not differ by domain.

### Interrater Reliability

Before adjudication, reviewers agreed on 44% to 72% of protocols across TARGET categories and on 36% to 92% across APPRAISE domains **(Figure 3)**. By published benchmarks,^38^ κ indicated poor to slight agreement for TARGET (weighted κ −0.28 to 0.16) and poor to moderate agreement for APPRAISE (κ −0.28 to 0.43), whereas Gwet’s coefficients indicated moderate to almost perfect agreement for TARGET (AC2 0.53 to 0.81) and poor to almost perfect agreement for APPRAISE (AC1−0.28 to 0.91). Agreement was low on every measure for reverse causation (36% agreement; AC1−0.28), time-related bias (52%; AC1 0.04), outcome misclassification (60%; AC1 0.37), and exposure misclassification (64%; AC1 0.32), indicating true disagreement rather than the κ paradox.

**Figure 3.**
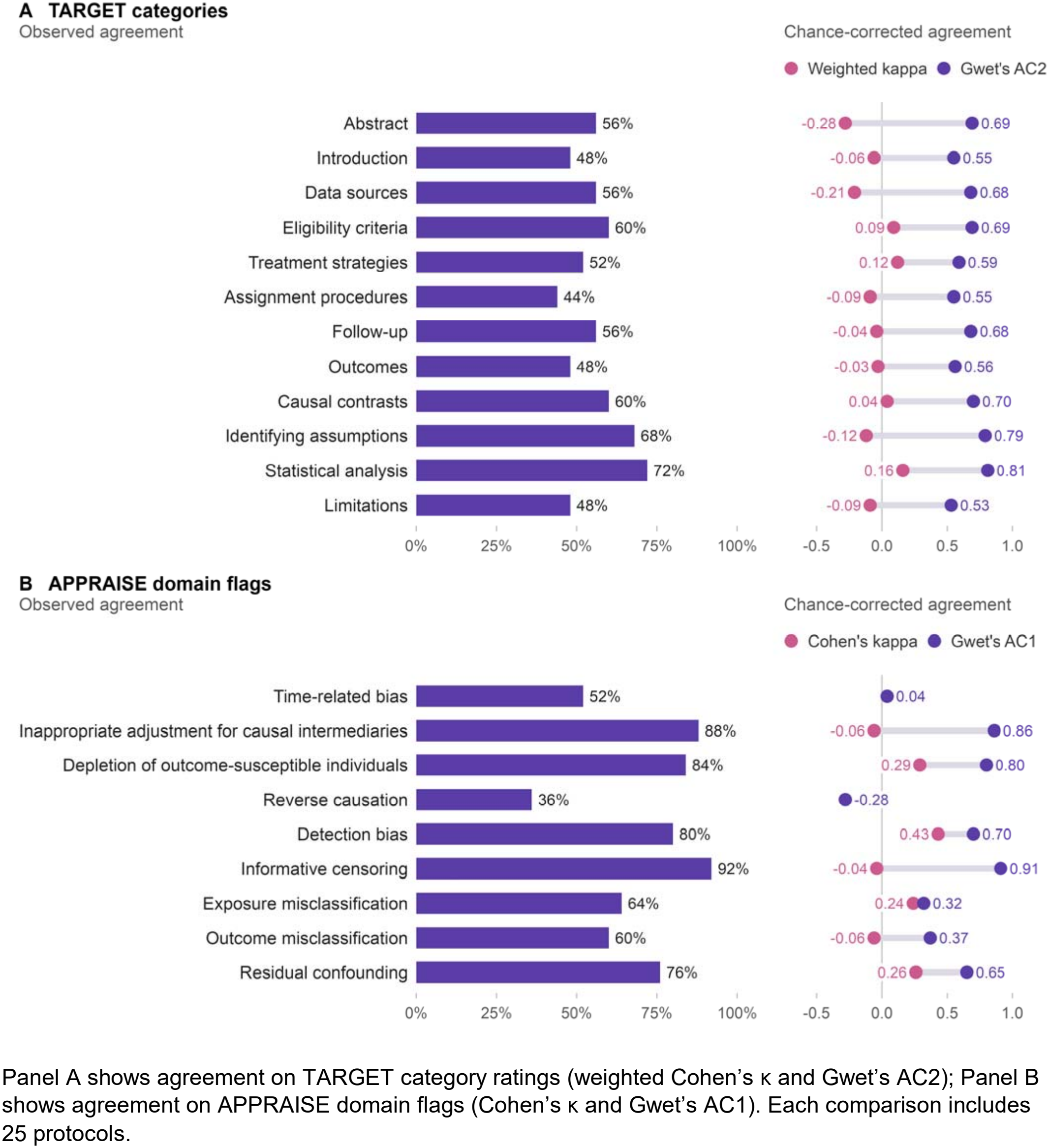
Agreement between the two primary reviewers, before adjudication. Panel A shows agreement on TARGET category ratings (weighted Cohen’s κ and Gwet’s AC2); Panel B shows agreement on APPRAISE domain flags (Cohen’s κ and Gwet’s AC1). Each comparison includes 25 protocols.

Which reviewer rated a protocol explained more variation in ratings than which protocol was rated (TARGET, 15% vs. 1%; APPRAISE, 12% vs. 6%), and reviewers’ discipline, degree, and attitudes toward AI did not explain these differences (**Tables S6 and S7**).

### Subgroup Analyses

High-complexity protocols had a lower share of fully specified categories (34% vs. 52% low and 54% moderate) and a higher share of flagged domains (38% vs. 26% and 32%). However, neither specification nor bias scores differed significantly by therapeutic area, question purpose, or complexity after Holm adjustment (all 6 adjusted P=1.00; **Table S3)**.

### Human-Written Reference Protocols

Mean specification adequacy was 55.1% (95% CI 35.7% to 74.5%) for the six human-written protocols and 81.5% (95% CI 78.2% to 84.9%) for AI-generated protocols (**Table S8**). In the human-written protocols, the median was 61.5% (IQR 51.7% to 64.4%), and 37% of TARGET items were fully specified, compared with 67% in the AI-generated protocols. Every protocol in both groups had at least one APPRAISE domain flagged, with a median of 2 in each group.

## DISCUSSION

A multi-agent AI system produced largely specified target trial emulation protocols for 25 novel drug safety, effectiveness, and benefit-risk questions, with a median of 2 of 9 bias domains flagged per protocol.

Although no protocol fully specified every category, the gaps were concentrated in identifying assumptions and statistical analysis. Nearly all categories were at least partially specified, meaning the agents addressed each element but often without enough detail to implement it. Similarly, Ompad and colleagues found that two off-the-shelf LLMs wrote well-formed study designs, but the substance of their responses varied across design components.^9^

High-complexity questions, such as whether to pause or switch treatment after an adverse event, are rarely studied in trials and are where target trial emulation is most needed. The system’s high-complexity protocols had a lower share of fully specified categories and a higher share of flagged domains than low- and moderate-complexity protocols, although the differences were not statistically significant. Early work suggests that LLMs can draft portions of statistical analysis plans but struggle when complex methods are needed.^42^ We also found that protocols that fully specified more of the design elements tied to a bias were less likely to be flagged for that bias. For example, a protocol that fully specified 1 of 4 related eligibility and follow-up items was flagged for depletion of outcome-susceptible individuals; a protocol that fully specified all 4 related items was not flagged.

Our study has several strengths. Prior evaluations of agentic systems and LLMs for causal inference used concordance with published emulations as the primary metric.^12^ We instead adapted two published tools, TARGET and APPRAISE, through modified-consensus methods, to assess protocol quality for questions without a reference answer.^43^ The protocols spanned three complexity levels, five therapeutic areas, and multiple drug classes and were rated by 20 reviewers and 5 expert adjudicators from 8 United States institutions.

Our study has limitations. First, our sample size limits the understanding of run-to-run variation, subgroup differences, and generalizability. Second, the first author developed the system, drafted the specification rubric, and was the investigator at each checkpoint, and two adjudicators who were study authors reviewed candidate research questions. We addressed observer bias by masking protocol source and using APPRAISE without modification, and investigator bias by documenting every checkpoint decision in audit logs. Third, the evaluation reflects the models available in 2026 (GPT-5.5 and GPT-5-mini); agents built on newer models may perform differently. Fourth, the candidate questions were generated with LLM assistance, and LLMs can favor their own outputs;^44^ however, the questions followed a structured rubric, underwent several rounds of independent expert review before protocol generation, and were drafted with a different model (GPT-5.6) from those used by the agents. Lastly, the human-written protocols predate the TARGET and HARPER guidelines.^20,27^ The lower specification scores we observed may reflect differences in reporting conventions, design quality, or both. With only six selected protocols, these estimates are exploratory and have limited generalizability.

Future research should quantify the methodological and engineering gains of the agentic architecture over general-purpose LLMs and its costs.^9^ Among runs with detailed records, we estimated that each protocol took about 35 minutes of computing time and cost approximately $3 in GPT-5.5 usage (**Methods S1**). Larger and more varied samples would enable comparisons by methodological complexity, question purpose, and therapeutic area. A masked comparison with human-written protocols for the same research questions would provide a benchmark for novel questions with no reference answer. Finally, implementing these protocols in real-world data is needed to establish their usability, particularly because misclassification flags may have reflected uncertainty about whether variables were available in the data.

## Conclusion

An epidemiology-specific multi-agent system drafted target trial emulation protocols for 25 novel drug safety, effectiveness, and benefit-risk questions. Over 95% of item ratings were at least partially specified, but identifying assumptions and statistical analysis were rarely fully specified, and every protocol was flagged for potential bias. Before this system is used to generate real-world evidence, studies should evaluate its scientific and efficiency gains over general-purpose LLMs and how human involvement changes final protocols.

## Data Availability

De-identified reviewer ratings, adjudicated consensus ratings, and analysis code are available from the corresponding author on reasonable request, subject to a data use agreement. The source code and agent prompts are not publicly available because of a pending patent application.

## Data and Code Availability

De-identified reviewer ratings, adjudicated consensus ratings, and analysis code are available from the corresponding author on reasonable request, subject to a data use agreement. The source code and agent prompts are not publicly available because of a pending patent application. The TARGET checklist and APPRAISE tool are published instruments.^21,22,42^ The human-written protocols are publicly available from their sources (**Methods S6**).

## ACKNOWLEDGMENTS

The authors gratefully acknowledge the reviewers and adjudicators who participated in this investigation.

## Use of Artificial Intelligence

Artificial intelligence (AI) tools (Claude Opus 5.5; high thinking) were used to assist with copy-editing, code, and figure development. These tools were not used to formulate scientific conclusions. AI tools do not meet criteria for authorship, and all authors take full responsibility for the content of the manuscript, including its accuracy, integrity, and adherence to journal standards.

## REFERENCES

1. Meinert CL. Clinical Trials: The Gold Standard for Evaluation of Therapy. Ophthalmology 1996;103(6):869–70.

2. Hernán MA, Dahabreh IJ, Dickerman BA, Swanson SA. The target trial framework for causal inference from observational data: Why and when is it helpful? Ann Intern Med 2025;178(3):402–7.

3. Hernán MA, Robins JM. Using Big Data to Emulate a Target Trial When a Randomized Trial Is Not Available. Am J Epidemiol 2016;183(8):758–64.

4. Hansford HJ, Cashin AG, Jones MD, et al. Reporting of Observational Studies Explicitly Aiming to Emulate Randomized Trials: A Systematic Review. JAMA Netw Open 2023;6(9):e2336023.

5. Ren Y, Jia Y, Liu L, et al. Design and Implementation of Observational Studies Emulating a Target Trial. JAMA Netw Open 2026;9(2):e2558262.

6. Sharp MK, Bertizzolo L, Rius R, Wager E, Gómez G, Hren D. Using the STROBE statement: survey findings emphasized the role of journals in enforcing reporting guidelines. J Clin Epidemiol 2019;116:26–35.

7. Hager P, Jungmann F, Holland R, et al. Evaluation and mitigation of the limitations of large language models in clinical decision-making. Nat Med 2024;30(9):2613–22.

8. Gorenshtein A, Omar M, Glicksberg BS, Nadkarni GN, Klang E. AI Agents in Clinical Medicine: A Systematic Review. 2025;

9. Ompad G, Wurst K, Ramcharran D, Hviid A, Bate A, Sessa M. Off-the-Shelf Large Language Models for Guiding Pharmacoepidemiological Study Design. Clin Pharmacol Ther 2026;119(5):1275–87.

10. Peykani P, Ghanidel S, Javadi-Sisi I, Snasel V, Mirjalili S. A Holistic Review of Agentic AI Frameworks, Applications, and Research Trajectories. Arch Comput Methods Eng [Internet] 2026 [cited 2026 June 18];Available from: 10.1007/s11831-026-10675-8

11. Hosseini S, Seilani H. The role of agentic AI in shaping a smart future: A systematic review. Array 2025;26:100399.

12. Li H, Pan W, Rajendran S, Zang C, Wang F. Empowering clinical trial design with agentic intelligence and real-world data. Nat Commun 2026;17(1):5501.

13. Kauffman J, Duan L, Gelman S, et al. Agentic Trial Emulation to Learn Health System-specific Drug Effects At Scale [Internet]. 2026 [cited 2026 Oct 27];2026.02.19.26346539. Available from: https://www.medrxiv.org/content/10.64898/2026.02.19.26346539v1

14. Wang SV, Schneeweiss S, RCT-DUPLICATE Initiative. Emulation of Randomized Clinical Trials With Nonrandomized Database Analyses: Results of 32 Clinical Trials. JAMA 2023;329(16):1376–85.

15. van Hal CA, Bernstam EV, Johnson TR. Review of tools to support Target Trial Emulation. J Biomed Inform 2025;171:104897.

16. 10 AI agent benchmarks [Internet]. [cited 2026 Mar 26];Available from: https://www.evidentlyai.com/blog/ai-agent-benchmarks

17. Kirgis P, Kapoor S, Schwartz A, et al. Can AI agents conduct open-ended AI research? Early evidence from two case studies [Internet]. 2026 [cited 2026 Oct 27];Available from: http://arxiv.org/abs/2607.27191

18. Holistic Evaluation of Language Models (HELM) [Internet]. [cited 2026 Mar 26];Available from: https://crfm.stanford.edu/helm/

19. Goddard K, Roudsari A, Wyatt JC. Automation bias: a systematic review of frequency, effect mediators, and mitigators. J Am Med Inform Assoc JAMIA 2012;19(1):121–7.

20. Wang SV, Pottegård A, Crown W, et al. HARmonized Protocol Template to Enhance Reproducibility of hypothesis evaluating real-world evidence studies on treatment effects: A good practices report of a joint ISPE/ISPOR task force. Pharmacoepidemiol Drug Saf 2023;32(1):44–55.

21. Rashidi E, Zion A, Ko SG, Hassoon A, G. Caleb Alexander, Mehta HB. Benchmarking Agentic AI-Generated Protocols Against Published Regulatory-Grade Trial Emulations. Pharmacoepidemiol Drug Saf 2026;35(Suppl 3):e70409.

22. Rashidi E. Completeness and Bias Profile of AI-Generated Target Trial Protocols Addressing Novel Drug Safety and Effectiveness Questions. 2026;

23. Zrineh A. Purposive sampling in research: Types, justifications, applications, and limitations. J Med Surg Public Health 2026;10:100249.

24. Hansford HJ, Cashin AG, Jones MD, et al. Development of the TrAnsparent ReportinG of observational studies Emulating a Target trial (TARGET) guideline. BMJ Open 2023;13(9):e074626.

25. Bykov K, Jaksa A, Lund JL, et al. APPRAISE: A Tool for Appraising Potential for Bias in Real-World Evidence Studies on Medication Effectiveness or Safety. Value Health 2025;28(12):1849–56.

26. Grassini S. Development and validation of the AI attitude scale (AIAS-4): a brief measure of general attitude toward artificial intelligence. Front Psychol 2023;14:1191628.

27. Cashin AG, Hansford HJ, Hernán MA, et al. Transparent Reporting of Observational Studies Emulating a Target Trial—The TARGET Statement. JAMA 2025;334(12):1084–93. 18. Strobe. Strobe. [cited 2026 Feb 22];Available from: https://www.strobe-statement.org/

29. Risk of bias tools - ROBINS-I V2 tool [Internet]. [cited 2026 Feb 22];Available from: https://www.riskofbias.info/welcome/robins-i-v2

30. Wang SV. Prediction of the PRONOUNCE Prostate Cancer Trial in Healthcare Claims Data [Internet]. clinicaltrials.gov; 2023 [cited 2026 Dec 13]. Available from: https://clinicaltrials.gov/study/NCT04897958

31. Bosch N. Comparative effectiveness of propylthiouracil versus methimazole among critically ill patients with thyroid storm: a target trial emulation. 2022 [cited 2026 Dec 13];Available from: https://osf.io/c72z9/overview

32. Bosch N. Comparative Effectiveness of Inhaled Epoprostenol and Nitric Oxide in Acute Hypoxemic Respiratory Failure: A Target Trial Emulation. 2022 [cited 2026 Dec 13];Available from: https://osf.io/xbmjk/overview

33. Wang SV. Replication of the INSPIRE Trial in Healthcare Claims Data [Internet]. clinicaltrials.gov; 2023 [cited 2026 Dec 13]. Available from: https://clinicaltrials.gov/study/NCT05179512

34. Wang SV. Replication of the VERO Osteoporosis Trial in Healthcare Claims Data [Internet]. clinicaltrials.gov; 2023 [cited 2026 Dec 13]. Available from: https://clinicaltrials.gov/study/NCT04879420

35. Nolde M, Ahn N, Dreischulte T, et al. The long-term risk for myocardial infarction or stroke after proton pump inhibitor therapy (2008-2018). Aliment Pharmacol Ther 2021;54(8):1033– 40.

36. Rosner B, Glynn RJ, Lee M-LT. The Wilcoxon signed rank test for paired comparisons of clustered data. Biometrics 2006;62(1):185–92.

37. Greenland S, Mansournia MA. Penalization, bias reduction, and default priors in logistic and related categorical and survival regressions. Stat Med 2015;34(23):3133–43.

38. Wongpakaran N, Wongpakaran T, Wedding D, Gwet KL. A comparison of Cohen’s Kappa and Gwet’s AC1 when calculating inter-rater reliability coefficients: a study conducted with personality disorder samples. BMC Med Res Methodol 2013;13:61.

39. Geijer M, Båth M, Wessman C. Some common statistical methods for assessing rater agreement in radiological studies. Acta Radiol 2025;66(6):675–83.

40. Baayen RH, Davidson DJ, Bates DM. Mixed-effects modeling with crossed random effects for subjects and items. J Mem Lang 2008;59(4):390–412.

41. Holland BS, Copenhaver MD. An Improved Sequentially Rejective Bonferroni Test Procedure. Biometrics 1987;43(2):417.

42. From Protocol to Analysis Plan: Development and Validation of a Large Language Model Pipeline for Statistical Analysis Plan Generation using Artificial Intelligence (SAPAI) | medRxiv [Internet]. [cited 2026 Nov 4];Available from: https://www.medrxiv.org/content/10.64898/2026.03.19.26348626v2

43. Strauss ME, Smith GT. Construct Validity: Advances in Theory and Methodology. Annu Rev Clin Psychol 2009;5:1–25.

44. Panickssery A, Bowman SR, Feng S. LLM Evaluators Recognize and Favor Their Own Generations.

45. Gatto NM, Campbell UB, Rubinstein E, et al. The Structured Process to Identify Fit-For-Purpose Data: A Data Feasibility Assessment Framework. Clin Pharmacol Ther 2022;111(1):122–34.

46. Schneeweiss S, Rassen JA, Brown JS, et al. Graphical Depiction of Longitudinal Study Designs in Health Care Databases. Ann Intern Med 2019;170(6):398–406.

47. Zuo H, Yu L, Campbell SM, Yamamoto SS, Yuan Y. The implementation of target trial emulation for causal inference: a scoping review. J Clin Epidemiol 2023;162:29–37.

48. Scola G, Chis Ster A, Bean D, Pareek N, Emsley R, Landau S. Implementation of the trial emulation approach in medical research: a scoping review. BMC Med Res Methodol 2023;23(1):186.

49. Moher D, Schulz KF, Simera I, Altman DG. Guidance for Developers of Health Research Reporting Guidelines. PLOS Med 2010;7(2):e1000217.

50. Abstracts of ISPEs 2026, 42nd International Conference, August 29–September 2, 2026, Milan. Pharmacoepidemiol Drug Saf 2026;35(S3):e70409.

51. Introducing ChatGPT [Internet]. OpenAI. 2024 [cited 2026 Dec 13];Available from: https://openai.com/index/chatgpt/

52. OSF [Internet]. [cited 2026 Dec 13];Available from: https://osf.io/registries/rwe/discover

53. Home | ClinicalTrials.gov [Internet]. [cited 2026 Dec 13];Available from: https://clinicaltrials.gov/

54. Rosenkranz GK. A note on the Hodges-Lehmann estimator. Pharm Stat 2010;9(2):162–7.

