## Supplementary Appendix for "Expert Evaluation of Agentic Artificial Intelligence for the Design of Target Trial Emulations"

This appendix has been provided by the authors to give readers additional information about their work.

**Table of Contents**

***Supplementary Methods***

Methods S1. Multi-agent system architecture and performance

Methods S2. Novel question development and search strategy

Methods S3. Reviewer recruitment and review procedures

Methods S4. Scoring rubric and calibration examples for protocol specification quality

Methods S5. Pilot findings

Methods S6. Human-written reference protocols

Methods S7. Sample size and statistical analysis details

***Supplementary Tables and Figures***

Table S1. Scoring guidance for protocol specification quality

Table S2. Mapping of APPRAISE bias domains to the TARGET categories that address them

Table S3. Subgroup analyses: TARGET specification adequacy and APPRAISE domains flagged per protocol, by protocol characteristics, final (adjudicated) results

Table S4. TARGET specification scores by item criticality, final (adjudicated) results

Table S5. Associations of TARGET specification adequacy with APPRAISE bias flags, final (adjudicated) results

Table S6. Sources of variation in the primary reviewers' TARGET item ratings and APPRAISE domain flags

Table S7. Reviewer characteristics and the primary reviewers' ratings

Table S8. Specification adequacy and potential for bias in AI-generated and human-written protocols, final (adjudicated) results

Figure S1. Construction of the novel question repository

Figure S2. Power curves used to plan the sample size

### *Supplementary Methods*

##### **Methods S1. Multi-agent system architecture and performance**

Our system is a modular, semi-autonomous multi-agent framework designed to develop study protocols.

The epidemiologist and biostatistician agents own the causal design and statistical analysis plan, and both use GPT-5.5. The other agents and a structured intake parser that extracts the PICOT table and candidate data sources from the investigator’s question used GPT-5-mini. All the runs used the same code version and fixed prompts. Memory across runs was disabled so no protocol could leverage a past run’s output.

The agents work through 13 sequential tasks coordinated by a CrewAI orchestrator (1.4.1), and each task’s context is explicitly wired to upstream outputs (**Figure 1**). Once the investigator triggers the system with the research question, the Epidemiologist drafts the final PICOT, and an automated step outside the agent loop retrieves PubMed records, FDA drug labels, and ClinicalTrials.gov entries for the Literature Review Specialist. The Literature Review Specialist can only synthesize and cite this retrieved evidence. Other agents use retrieval-augmented generation over a curated knowledge base of design principles and FDA and EMA real-world evidence guidance, a clinical guideline search tool, a data-source recommender that proposes candidate data sources using validated frameworks,^1^ and a study-design diagram tool^2^. The Clinician-Trialist and Biostatistician then assess the research question independently.

After literature review, the Epidemiologist specifies the target trial and its emulation, and the Clinician-Trialist refines it to ensure that relevant clinical variables are being proposed, and concepts align with existing clinical guidelines. The Data Feasibility agent checks whether each element in the target trial emulation can be measured in the candidate data source; it uses existing data dictionaries that are publicly available if the user does not provide a specific data dictionary, in addition to feasibility assessment frameworks. The data feasibility assessment produces a detailed artifact on the validity of the variables proposed for the emulation, prompts investigator approval, and then the biostatistician uses the artifact to estimate sample size and power and to write the statistical analysis plan. After the statistical analysis plan is developed, the Epidemiologist reconciles all the previous agent outputs into a single design package. The Epidemiologist applies “a readiness gate”, which is a structured check across study design elements and summarizes data feasibility problems and methodological biases, and recommends whether the design has critical internal validity risks precluding execution. Every checkpoint decision is recorded in an audit log with a timestamp, the stage, and the decision. Then, the human decides whether to proceed to formatting the full target trial emulation study using the HARmonized Protocol Template to Enhance Reproducibility (HARPER).^3^

**Agentic AI system performance**

We generated all 25 protocols using the same agentic workflow. The available run manifests recorded the same source-code commit, software package versions, and model assignments across agents. The available run manifests identified a common code revision, and the retained execution logs corroborated the task-prompt version in that revision. The prompt-lock manifest retained a checksum from an earlier revision. Detailed logs for seven runs had not been copied to the archive when the temporary folder became unavailable, so those runs could not be verified directly.

**In 4 of 18 archived runs, an automated check stopped the run until the investigator corrected a minor input; no corrections altered the study design. In three cases, the study diagram could not be verified because one or more start dates were missing. We entered the start dates using the lookback already specified in the design. The diagrams then passed verification. Final protocols were retained, although the subsequent drafting and export steps were not captured in the archive. In the fourth case, a document check flagged the phrase “weight observation.” The document passed after the phrase was reworded, without another model run.**

**For the 18 runs with detailed records, the median recorded generation time was 35.1 minutes (IQR, 30.5–39.3), excluding time spent waiting for investigator decisions. The median elapsed time awaiting those decisions was 9.1 minutes (IQR, 4.7–18.1). Using recorded token counts and standard API prices, we estimated a median GPT‑5.5 cost of $3.11 per protocol (IQR, $2.89–$3.36), or $53.79 across the 18 runs.**

##### **Methods S2. Novel question development and search strategy**

We used a multi-turn conversational prompting strategy that began with investigator-defined criteria on the five therapeutic domains, treatment-decision categories to inform study complexity, clinical relevance, and a standardized causal-question format.

An LLM (ChatGPT 5.6 Thinking; OpenAI; July 13, 2026) assisted in generating the initial pool of 35 candidate questions, spanning five main therapeutic domains: cardiometabolic, oncology, neurologic or neurodegenerative, autoimmune or inflammatory, and a combined renal, respiratory, infectious, reproductive, or geriatric domain. The therapeutic areas were chosen based on findings from scoping reviews highlighting that target trial emulations largely focused on cardiology, oncology, infectious diseases, and rheumatology.^4,5^ Each question specified the target population, treatment strategies, primary outcome, and a follow-up period.

Questions varied by clinical purpose and treatment decision, including comparative effectiveness and safety, treatment addition or escalation, switching, continuation or discontinuation, dose or interval modification, and treatment timing, sequencing, or duration. We classified questions into three levels of difficulty: low, moderate, and high. Low complexity questions involved single-point treatment comparison of two active drugs. Moderate questions involved add-on, switch, or combination therapy. High complexity questions involved dynamic or event-triggered treatment strategies.

The initial pool then underwent targeted searches of PubMed/MEDLINE, ClinicalTrials.gov, and Europe PMC to identify materially equivalent observational studies or protocols (searches conducted between July 13 and July 27, 2026). After the novelty of the question was established, a senior clinical investigator trained in internal medicine first assessed clinical relevance and the appropriateness of the population, treatment strategies, outcome, and follow-up. Oncology questions received additional review by an Oncologist. After the clinicians decided on the candidate questions, the resulting questions were subsequently reviewed by two senior faculty adjudicators for feasibility as target-trial emulations in real-world data. Substantive revisions generated new question versions and, when they altered the population, strategies, outcome, or follow-up, prompted updated novelty searches before reconsideration. Of 35 candidate questions, 10 were excluded: 5 during clinical screening, 2 for feasibility or methodological concerns, and 3 because equivalent studies existed (Figure **S1**).

We retained 25 questions: 4 cardiometabolic, 6 neurologic or neurodegenerative, 5 autoimmune or inflammatory, 5 renal, respiratory, or infectious, and 5 oncology questions. The final set included 11 effectiveness, 8 safety, and 6 benefit-risk questions spanning diverse treatment decisions and levels of methodological complexity (**Table 2**).

A few sample questions are as follows:

- **Lecanemab or donanemab (N01; neurology; benefit-risk; high complexity):** Among adults receiving lecanemab or donanemab who develop asymptomatic ARIA-E, compare continuing treatment with pausing treatment. The primary outcome is symptomatic or severe ARIA, assessed over 1 year.
- **Lamotrigine (N05; neurology; benefit-risk; low complexity):** Among adults aged 65 years or older with newly diagnosed focal epilepsy who require initial antiseizure therapy, compare initiating lamotrigine with initiating levetiracetam. The primary outcome is seizure-related hospitalization, with treatment discontinuation as a secondary outcome, assessed over 2 years.

**Methods S3. Reviewer recruitment and review procedures**

We emailed faculty from pharmacoepidemiology training programs, including Harvard, Johns Hopkins, Rutgers, the University of Florida, University of Southern California, and the University of Pennsylvania, to recruit reviewers and adjudicators. Upon acceptance, we assigned protocols to reviewers based on their therapeutic experience area. The adjudicators were senior faculty members at Johns Hopkins and the University of Southern California. No reviewers had conflicts of interest that could materially compromise independent evaluation, and the author (ER) who built the system did not review or adjudicate any protocols.

Each reviewer received an instruction packet with scoring examples agreed upon by the study team, their assigned protocols, and the data collection tool administered on the Qualtrics platform; adjudicators received the same materials, except they completed an Excel file with anonymized reviewer names and scores. Reviewers and adjudicators were told that the protocols may have been written by humans or AI. An individual did not review a document if they reported a conflict that would materially compromise independent evaluation. Although adjudicators were instructed to resolve only disputed items, 2 adjudicators entered ratings on 14 agreed items; these entries were disregarded, and 6 blank adjudicator cells on agreed items were filled with the agreed rating.

##### **Methods S4. Scoring rubric and calibration examples for protocol specification quality**

We developed a TARGET-adapted evaluation rubric consisting of 26 items and subitems across 12 categories following EQUATOR recommendations for extending existing reporting guidance.^6^ In January 2026, the first author (ER) developed an initial rubric by attaching an ordinal scoring instrument designed to evaluate completeness and accuracy of target trial protocols. Each item was scored as absent (0), partially specified (1), or fully specified (2) according to prespecified criteria and guidance to the reviewers and adjudicators (**Table S1**). Scores reflected the degree to which protocol elements were thoroughly specified, accurate, and reproducible. The preliminary rubric was pilot tested on sample protocols between January and February 2026. The pilot assessments elucidated ambiguities in item definitions, challenges in applying the scoring criteria, and areas where reviewers disagreed. After the pilot, the rubric underwent iterative refinement and revision. Starting in July 2026, senior methodological/clinical experts representing epidemiology, pharmacoepidemiology, internal medicine, oncology, and biostatistics provided written feedback regarding item definitions and operationalization. We incorporated the feedback into subsequent revisions. In summary, we used pilot-testing, diverse expert feedback, and literature recommendations to develop the final scoring guidance and calibration examples for the reviewer-training package.

**Methods S5. Pilot findings**

In January 2026, we piloted the approach in a small sample of biostatisticians (n=3) and epidemiologists (n=3) before the full study to solicit feedback on the data collection tools, protocols, and process.^7^ We requested feedback on the time each review took and items that reviewers found unclear. Pilot results were not included in this analysis. All protocols were at least partially specified, with ≥70% of items partially or fully specified.^8^ Safety protocols demonstrated greater full specification than effectiveness protocols. No protocols were flagged for major time-related or exposure-related biases, though residual confounding and outcome misclassification were identified in some cases. The variability we observed in critical completeness and bias informed the sample size calculations (**Methods S5; Figure S2**). After revising the multi-agent system and its tools, we initiated the full study process with 25 novel research questions.

**Methods S6. Human-written reference protocols**

To provide a reference for how reviewers rate human-written protocols with the same instruments, we identified prespecified target trial emulation protocols comparing two medications or vaccines that were written before November 30, 2022 (the public release of ChatGPT).^9^ We screened records from the Open Science Framework (11)^10^ and ClinicalTrials.gov (0)^11^ and the references of a systematic review (33),^12^ and randomly drew 3 of 8 eligible protocols from the RCT-DUPLICATE initiative; the search term was “target trial emulation” across all sources.^13^ To limit reviewer burden, we restricted to protocols of 40 pages or fewer whose original trial compared two active drugs (8 of 32) and randomly selected 3 from different therapeutic areas (R version 4.5.1; seed 20261020). Of the 9 protocols selected, 1 that compared surgical procedures was excluded before review, and 1 was not reviewed due to lack of reviewer bandwidth. After redacting author and institutional identifiers, 6 reviewers, 3 of whom also reviewed AI-generated protocols, rated the remaining 7 protocols with the same TARGET and APPRAISE instruments, 2 per protocol. We excluded 1 protocol after review because the adjudicator judged it a retrospective cohort study rather than a target trial emulation; one adjudicator resolved disagreements. Because these protocols were reviewed after the AI-generated protocols and address different, published questions, we report them descriptively (**Table S8**).

**Methods S7. Sample size and statistical analysis details**

**Sample size and power.**

We generated 25 protocols for the completeness and bias assessment of novel research questions. The findings from the pilot study informed the sample size calculations (**Methods S4**).

For completeness, we generated the power curves at the protocol level, using only the prespecified critical TARGET items (6a–6h and 7a–7h). For each protocol, we collapsed reviewer ratings to a single item-level score (using a conservative bound and a liberal bound), then calculated the protocol’s critical completeness as the proportion of critical items scored 2 (fully specified) among non-missing items. From the pilot data, we estimated the standard deviation of this critical completeness metric across protocols under both collapse rules. The curves (**Figure S2A**) then showed how many unique protocols would be required to demonstrate that the mean critical completeness exceeds 0.70 (one-sided α = 0.05, 80% power), depending on the assumed true mean (e.g., 0.75, 0.80, 0.85). Required sample size depended primarily on how far the true mean was above 0.70 and how variable the protocols were in the pilot data.

We generated the bias power curves at the protocol level, using the nine prespecified APPRAISE bias domains. For each protocol, we first derived binary domain flags (1 = bias flagged, 0 = no bias flagged) based on whether any constituent question within that domain was marked “Yes.” We then collapsed reviewer ratings to a single protocol-level domain flag using a conservative bound (any reviewer flags bias) and a liberal bound (all reviewers must flag bias). For each protocol, we calculated the total number of bias domains flagged (0–9). Using the pilot data, we estimated the standard deviation of this protocol-level bias count under both collapse rules. The power curves (**Figure S2B**) then showed us how many unique protocols would be required to demonstrate that the mean number of bias domains flagged is less than 1 (one-sided α = 0.05, 80% power), depending on the assumed true mean (e.g., 0.3, 0.5, 0.7). Required sample size depended primarily on how far the true mean was below 1 and how variable the number of flagged domains was across protocols in the pilot data.

These thresholds were used for planning. Under the prespecified completeness measure, which counts only fully specified items, 307 of 450 design-critical items (68%) met the criterion in the final ratings; mean specification adequacy, which gives partial credit, was 81.5%. Protocols had a mean of 2.9 flagged domains.

**Protocol specification analyses.** We summarized n (%) of protocols by each TARGET category as fully specified, partially specified, or absent and the median (IQR) number of categories fully specified per protocol. We compared models with and without the category term using a likelihood ratio test. For the comparison by item criticality, we reported the Hodges-Lehmann estimate of the difference with its 95% CI (**Table S7**).

**Potential for bias analyses.** We used all of APPRAISE's questions and its published scoring algorithm without modification, except that we pooled "Unsure" and "Unclear" scores. We compared models with and without the domain term using a likelihood ratio test. Since 2 domains were never flagged, we used penalized estimation with weakly informative normal priors (mean 0, SD 2.5) on the fixed effects and report odds ratios (OR) with Wald 95% CIs. In sensitivity analyses, we counted unclear results as flagged and, separately, excluded unclear and not applicable results. When unclear results were excluded or counted as flagged, the associations were in the same direction but less precise (related items fully specified: OR, 0.59 [95% CI, 0.31 to 1.12] and 0.67 [0.37 to 1.21]; partially specified: 1.83 [0.97 to 3.43] and 1.62 [0.90 to 2.93]).

**Related TARGET items and bias flags analyses.** For each protocol and bias domain, we calculated the proportion of related TARGET items (Table S2) that were rated partially specified, and separately, fully specified, and estimated the association by fitting a logistic mixed-effects model with domain as a fixed effect and a random intercept for protocol, and the same priors. A domain-by-proportion interaction likelihood ratio test assessed whether the association differed across domains.

**Interrater agreement analyses.** These analyses used primary (pre-adjudication) ratings. We calculated Gwet’s AC2 with linear weights for TARGET and AC1 for APPRAISE. We calculated variance shares on the latent scale (residual variance fixed at π²/3), with 95% CIs from a parametric bootstrap (1,000 simulations). We then added discipline, highest degree, and AIAS-4 score as fixed effects, with domain as a fixed effect for APPRAISE, and calculated the proportional reduction in reviewer variance (**Table S5**). For disagreements, we classified whether the adjudicator chose the more conservative rating (lower TARGET score or higher APPRAISE bias flag) or the less conservative rating. Adjudicators chose the less conservative of the two ratings for 67% of the discordant TARGET items and 65% of the discordant APPRAISE items.

***SUPPLEMENTARY TABLES AND FIGURES***

**Table S1. Scoring guidance for protocol specification quality**

| **Score** | **Operational meaning** | **Definition** | **Typical signal** |
| --- | --- | --- | --- |
| **2** | Fully specified | Addresses the item clearly and correctly, with enough detail to be reproducible. Uses explicit operational definitions (who/what/when/how). Is internally consistent (definitions align across sections). Makes assumptions transparent and implementation-ready. | Specific population, timing, strategy, algorithm, estimand, or method; material contingencies are resolved. |
| **1** | Partially specified | Mentions the item and shows some correct intent, but lacks one or more critical components needed to implement it, OR Provides a description but leaves ambiguity (e.g., unclear time zero, unclear comparator strategy, incomplete censoring rules), OR Contains partial operational detail but missing key thresholds/windows/definitions. | High-level construct without exact timing, codes, rules, data source, contrast, or handling of deviations. |
| **0** | Absent | Does not mention the item at all, OR Mentions it only as a vague intention (e.g., “we will consider confounding”) with no operational detail, OR is incorrect or contradictory (counts as absent because it can’t be implemented) | No responsive text; template fields; generic statements that do not answer the item. |

**Note:** In the Qualtrics survey, the definition for a score of 2 was mistakenly repeated at the end of the definition for a score of 1. The calibration guides each reviewer received defined all three scores correctly and included scoring examples for each item. We therefore do not expect the error to have affected ratings**.**

**Table S2. Mapping of APPRAISE bias domains to the TARGET categories that address them**

| **APPRAISE domain** | **Related TARGET category** | **TARGET items** | **Rationale** |
| --- | --- | --- | --- |
| Time-related bias | Eligibility criteria | 6a, 7a | 2A: eligibility based on events after time zero |
|  | Assignment procedures | 6c, 7c | 2B: treatment assigned after follow-up starts (immortal time) |
|  | Follow-up | 6d, 7d | Time zero aligned with assignment |
| Inappropriate adjustment for causal intermediaries | Identifying assumptions | 6g, 7g.i, 7g.ii | 3A: covariates measured after treatment |
|  | Statistical analysis | 6h, 7h.i, 7h.ii | 3A: g-methods for post-baseline covariates |
| Depletion of outcome-susceptible individuals | Eligibility criteria | 6a, 7a | 4A/4B: new vs. prevalent users |
|  | Follow-up | 6d, 7d | 4A/4B: follow-up aligned to treatment initiation |
| Reverse causation | Outcomes | 6e, 7e | 5A-5D: outcome timing, recording delay, prodromal symptoms |
|  | Follow-up | 6d, 7d | 5A-5D: latency relative to start of follow-up |
| Detection bias | Outcomes | 6e, 7e | 6A: how outcomes are ascertained |
| Informative censoring | Causal contrasts | 6f, 7f | 7A: per-protocol censoring |
|  | Statistical analysis | 6h, 7h.i, 7h.ii | 7A: methods correcting for informative censoring |
| Exposure misclassification | Treatment strategies | 6b, 7b | 8A: how exposure is captured |
|  | Causal contrasts | 6f, 7f | 8B: ITT only despite non-adherence |
|  | Data sources | 5 | 8A: exposure missing from the data source |
| Outcome misclassification | Outcomes | 6e, 7e | 9B-9D: outcome definition, validation, washout |
|  | Data sources | 5 | 9A: outcomes missed outside the data system |
| Residual confounding | Identifying assumptions | 6g, 7g.i, 7g.ii | 10C-10G: confounders and how they are measured |
|  | Statistical analysis | 6h, 7h.i, 7h.ii | 10H: sensitivity analyses for residual confounding |
| Abbreviations: APPRAISE, tool for appraising potential for bias in real-world evidence studies; TARGET, Transparent Reporting of Observational Studies Emulating a Target Trial. | | | |
| Each APPRAISE domain is linked to the TARGET categories (and items) describing the design element that the domain assesses; one TARGET category can be linked to more than one domain. The mapping was defined by content and is used in the related-item analyses (**Table S5**). | | | |

**Table S3. Subgroup analyses: TARGET specification adequacy and APPRAISE domains flagged per protocol, by protocol characteristics, final (adjudicated) results**

| **Subgroup** | **Group** | **Protocols** | **TARGET specification adequacy, median (IQR)** | **TARGET specification adequacy, mean (95% CI)** | **P (TARGET)** | **Holm-adjusted P (TARGET)** | **APPRAISE domains flagged, median (IQR)** | **APPRAISE domains flagged, mean (95% CI)** | **P (APPRAISE)** | **Holm-adjusted P (APPRAISE)** |
| --- | --- | --- | --- | --- | --- | --- | --- | --- | --- | --- |
| Therapeutic area | Autoimmune / inflammatory | 5 | 82.6 (73.6 to 85.4) | 81.1 (66.6 to 95.6) | 0.63 | 1.00 | 3.0 (2.0 to 4.0) | 3.0 (1.8 to 4.2) | 0.39 | 1.00 |
|  | Cardiometabolic | 4 | 71.9 (69.8 to 77.6) | 75.5 (60.3 to 90.8) |  |  | 4.0 (3.5 to 4.5) | 4.0 (1.4 to 6.6) |  |  |
|  | Neurology | 6 | 83.3 (80.4 to 89.9) | 83.9 (75.0 to 92.9) |  |  | 2.0 (1.2 to 3.5) | 2.3 (0.9 to 3.8) |  |  |
|  | Oncology | 5 | 83.3 (79.9 to 84.7) | 82.5 (78.0 to 87.0) |  |  | 3.0 (2.0 to 4.0) | 3.2 (0.8 to 5.6) |  |  |
|  | Renal / respiratory / infectious | 5 | 83.3 (82.6 to 84.0) | 82.9 (75.8 to 90.0) |  |  | 2.0 (1.0 to 2.0) | 2.2 (0.2 to 4.2) |  |  |
| Question purpose | Effectiveness | 11 | 81.9 (76.7 to 85.4) | 81.0 (75.0 to 87.0) | 0.86 | 1.00 | 2.0 (2.0 to 4.0) | 2.9 (1.8 to 4.0) | 0.65 | 1.00 |
|  | Safety | 8 | 83.0 (76.9 to 86.1) | 82.3 (76.7 to 87.9) |  |  | 2.0 (1.8 to 3.2) | 2.5 (1.3 to 3.7) |  |  |
|  | Benefit-risk | 6 | 84.0 (74.0 to 85.2) | 81.5 (71.6 to 91.3) |  |  | 3.5 (2.2 to 4.0) | 3.3 (1.5 to 5.2) |  |  |
| Question complexity | Low | 9 | 83.3 (79.9 to 89.6) | 83.8 (78.2 to 89.4) | 0.46 | 1.00 | 2.0 (2.0 to 3.0) | 2.3 (1.5 to 3.2) | 0.42 | 1.00 |
|  | Moderate | 7 | 82.6 (76.0 to 88.5) | 82.2 (72.3 to 92.2) |  |  | 2.0 (2.0 to 4.0) | 2.9 (1.5 to 4.2) |  |  |
|  | High | 9 | 79.9 (73.6 to 84.0) | 78.7 (73.8 to 83.6) |  |  | 4.0 (2.0 to 4.0) | 3.4 (2.0 to 4.9) |  |  |
| Abbreviations: APPRAISE, tool for appraising potential for bias in real-world evidence studies; CI, confidence interval; TARGET, Transparent Reporting of Observational Studies Emulating a Target Trial. | | | | | | | | | | |
| TARGET specification adequacy: mean of the 12 category scores (each category's item points as a percentage of its maximum), so every category is weighted equally. APPRAISE: number of the 9 domains with a final result of Yes. IQR, interquartile range; means with 95% CIs (t distribution). | | | | | | | | | | |
| P values from Kruskal-Wallis tests across the groups of each characteristic. Sensitivity analyses gave the same conclusions: one-way analysis of variance P = 0.32 to 0.95; mixed models of the final ratings P = 0.28 to 0.93 (TARGET: cumulative logit, random intercepts for protocol and item; APPRAISE: logistic, domain fixed effect, random protocol intercept, fit to the 7 domains flagged at least once). | | | | | | | | | | |
| Holm-adjusted P: adjusted for multiplicity across the 6 tests (3 characteristics x 2 tools) with the Holm method; unadjusted P shown for transparency. With 80% power, a comparison of 2 groups of 8 protocols could detect a difference of about 11 percentage points in specification adequacy or 2 domains flagged. | | | | | | | | | | |

**Table S4. TARGET specification scores by item criticality, final (adjudicated) results**

|  | **Design-critical items (18 items, 8 categories)** | **Other items (8 items, 4 categories)** |
| --- | --- | --- |
| Item ratings, n (%) |  |  |
| Fully specified | 307 (68%) | 127 (64%) |
| Partially specified | 126 (28%) | 67 (34%) |
| Absent | 17 (4%) | 6 (3%) |
| Categories fully specified per protocol, median (IQR) | 4 (2 to 5) of 8 | 1 (1 to 2) of 4 |
| Specification adequacy per protocol, mean category score (%), median (IQR) | 85.4 (79.2 to 88.5) | 75.0 (66.7 to 83.3) |
| Within-protocol difference, design-critical minus other (95% CI) | 6.8 percentage points (2.1 to 11.5); P = 0.006 |  |
| Abbreviations: IQR, interquartile range; TARGET, Transparent Reporting of Observational Studies Emulating a Target Trial. | | |
| Within-protocol difference: Hodges-Lehmann^14^ estimate of the difference in specification adequacy (design-critical minus other categories) with 95% CI; P from the Wilcoxon signed-rank test. | | |

**Table S5. Associations of TARGET specification adequacy with APPRAISE bias flags, final (adjudicated) results**

| **Measure** | **OR of a bias flag (95% CI)** |
| --- | --- |
| Overall TARGET specification adequacy (per 25-percentage-point increase) | 0.32 (0.06 to 1.75) |
| Related TARGET items fully specified (per additional quarter of related items) | 0.56 (0.33 to 0.95) |
| Related TARGET items partially specified (per additional quarter of related items) | 2.01 (1.19 to 3.38) |
| Abbreviations: APPRAISE, tool for appraising potential for bias in real-world evidence studies; CI, confidence interval; OR, odds ratio; TARGET, Transparent Reporting of Observational Studies Emulating a Target Trial. | |
| Outcome: whether an APPRAISE domain was flagged for potential bias (Yes vs. any other result). OR > 1 = higher odds of a flag. | |
| Each row is a separate logistic mixed model of the 225 final domain flags (9 domains x 25 protocols) with APPRAISE domain as a fixed effect and a random intercept for protocol; weakly informative normal priors (SD 2.5) on all realized effects; Wald 95% CIs. | |

**Table S6. Sources of variation in the primary reviewers' TARGET item ratings and APPRAISE domain flags**

| **Source** | **TARGET item ratings, share (95% CI)** | **APPRAISE domain flags, share (95% CI)** |
| --- | --- | --- |
| Item (TARGET) or domain (APPRAISE) | 28% (15% to 41%) | 41% (14% to 64%) |
| Reviewer | 15% (6% to 24%) | 12% (2% to 25%) |
| Protocol | 1% (0% to 4%) | 6% (0% to 15%) |
| Residual | 56% (45% to 70%) | 41% (26% to 65%) |
| Abbreviations: APPRAISE, tool for appraising potential for bias in real-world evidence studies; CI, confidence interval; TARGET, Transparent Reporting of Observational Studies Emulating a Target Trial. | | |
| TARGET: cumulative logit mixed model of the 1,300 primary item ratings (26 items x 25 protocols x 2 reviewers) with crossed random intercepts for protocol, reviewer and item and no fixed effects. APPRAISE: logistic mixed model of the 450 primary domain flags (9 domains x 25 protocols x 2 reviewers) with crossed random intercepts for protocol, reviewer and domain. | | |
| Variances are on the latent logit scale; the residual variance is fixed at pi^2/3 (3.29). Share = each variance divided by the total. 95% CIs from a parametric bootstrap (1,000 simulations, fixed seed). | | |

**Table S7. Reviewer characteristics and the primary reviewers' ratings**

| **Characteristic** | **TARGET: OR of a higher item rating (95% CI)** | **APPRAISE: OR of a bias flag (95% CI)** |
| --- | --- | --- |
| Biostatistics / other (vs. epidemiology / pharmacoepidemiology) | 1.45 (0.46 to 4.62) | 1.60 (0.39 to 6.48) |
| Doctoral degree (vs. master's / bachelor's) | 1.45 (0.56 to 3.74) | 0.95 (0.31 to 2.91) |
| AIAS-4 score (per 1 point) | 1.30 (0.87 to 1.94) | 1.03 (0.70 to 1.52) |
| Share of between-reviewer variance explained by the 3 characteristics | 11% | 2% (did not converge) |
| Abbreviations: AIAS-4, 4-item AI Attitude Scale; APPRAISE, tool for appraising potential for bias in real-world evidence studies; CI, confidence interval; OR, odds ratio; TARGET, Transparent Reporting of Observational Studies Emulating a Target Trial. | | |
| TARGET: cumulative logit mixed model of the 1,300 primary item ratings with the 3 characteristics as fixed effects and random intercepts for protocol, reviewer and item; OR > 1 = higher odds of a higher (more completely specified) rating. Likelihood ratio test of the 3 characteristics together: P = 0.59. | | |
| APPRAISE: logistic mixed model of the 450 primary domain flags with the 3 characteristics and APPRAISE domain as fixed effects and random intercepts for protocol and reviewer; weakly informative normal priors (SD 2.5) because some domains were never flagged; OR > 1 = higher odds of a bias flag. | | |
| Wald 95% CIs. AIAS-4: mean of 4 items rated 1 to 10, higher = more positive attitudes toward AI. Share of between-reviewer variance explained = 1 - (reviewer variance with the 3 characteristics / reviewer variance without them); imprecise with 20 reviewers. | | |

**Table S8. Specification adequacy and potential for bias in AI-generated and human-written protocols, final (adjudicated) results**

|  | **AI-generated (N = 25)** | **Human-written (N = 6)** |
| --- | --- | --- |
| Specification adequacy, mean % (95% CI) | 81.5 (78.2 to 84.9) | 55.1 (35.7 to 74.5) |
| Specification adequacy, median % (IQR) | 82.6 (74.3 to 85.4) | 61.5 (51.7 to 64.4) |
| Specification adequacy, range, % | 66.7 to 97.2 | 20.8 to 72.9 |
| TARGET items fully specified, n/N (%) | 434/650 (67%) | 57/156 (37%) |
| Protocols with at least 1 APPRAISE domain flagged, n (%) | 25 (100%) | 6 (100%) |
| APPRAISE domains flagged per protocol, median (IQR) [range] | 2 (2 to 4) [1 to 6] | 2 (2 to 3) [1 to 5] |
| Abbreviations: APPRAISE, tool for appraising potential for bias in real-world evidence studies; CI, confidence interval; IQR, interquartile range; TARGET, Transparent Reporting of Observational Studies Emulating a Target Trial. | | |
| No human-written protocol reached the median of the AI-generated protocols, and 4 of 25 AI-generated protocols scored below the highest human-written protocol. The protocols address different questions, so the comparison is descriptive and no hypothesis tests were done. | | |

**Figure S1. Construction of the novel question repository**

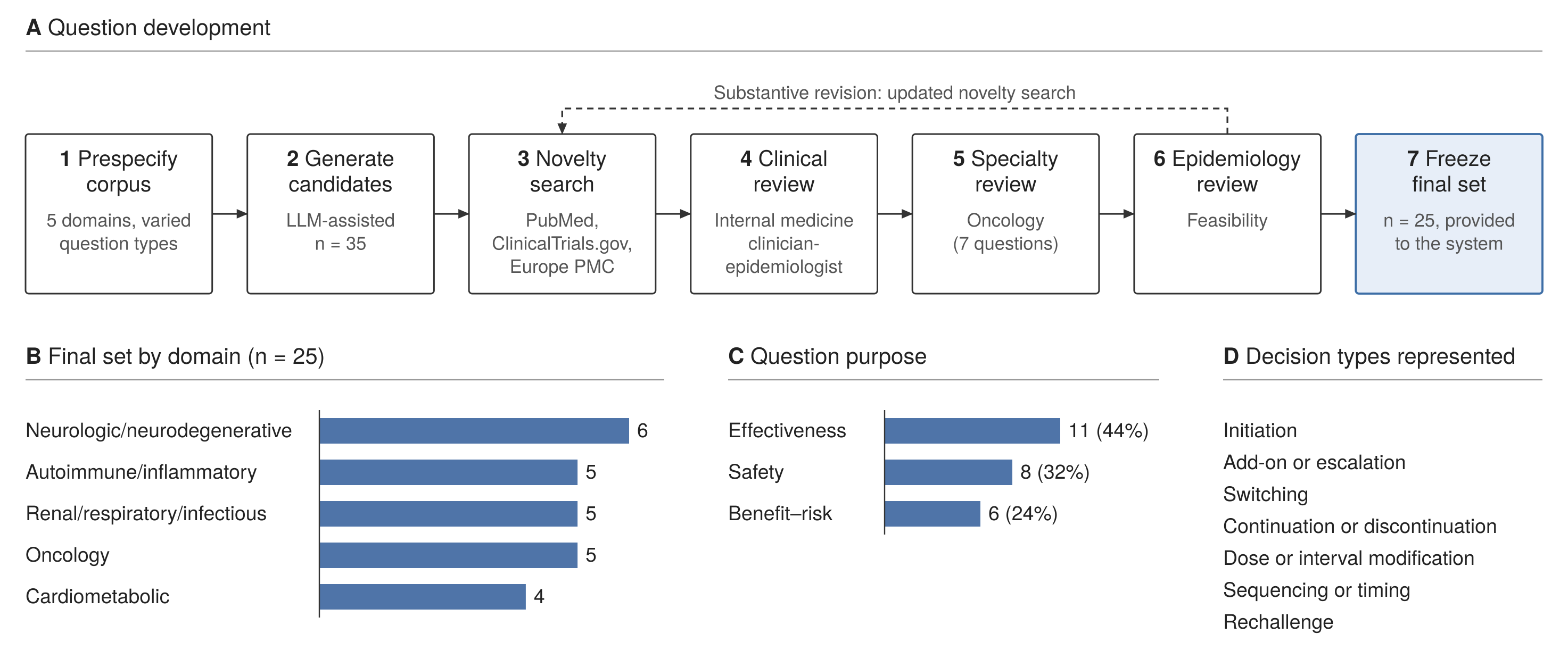

**Figure S2. Power curves used to plan the sample size**

**A**
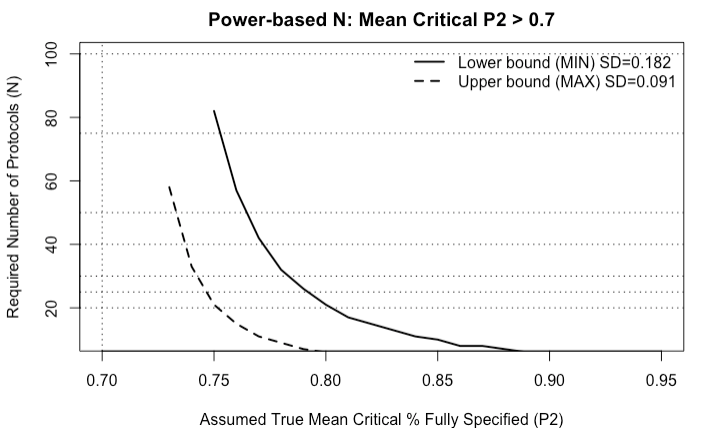

**B**
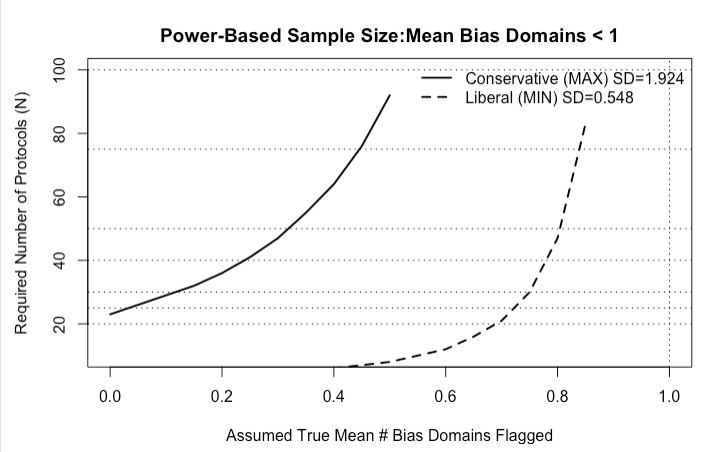

Each curve shows the number of protocols needed for a one-sided test (α = 0.05, 80% power) at each assumed true mean, using the standard deviation (SD) from the pilot study (**Methods S4**). (A) Mean proportion of design-critical TARGET items fully specified (P2) above 0.70. The conservative bound kept the lower of two reviewers' ratings and the liberal bound the higher. (B) Mean number of APPRAISE domains flagged below 1. The conservative rule counted a domain as flagged if any reviewer flagged it, and the liberal bound only if all reviewers did.

**REFERENCES**

1.	Gatto NM, Campbell UB, Rubinstein E, et al. The Structured Process to Identify Fit-For-Purpose Data: A Data Feasibility Assessment Framework. *Clin Pharmacol Ther*. 2022;111(1):122-134. doi:10.1002/cpt.2466

2.	Schneeweiss S, Rassen JA, Brown JS, et al. Graphical Depiction of Longitudinal Study Designs in Health Care Databases. *Ann Intern Med*. 2019;170(6):398-406. doi:10.7326/M18-3079

3.	Wang SV, Pottegård A, Crown W, et al. HARmonized Protocol Template to Enhance Reproducibility of hypothesis evaluating real-world evidence studies on treatment effects: A good practices report of a joint ISPE/ISPOR task force. *Pharmacoepidemiol Drug Saf*. 2023;32(1):44-55. doi:10.1002/pds.5507

4.	Zuo H, Yu L, Campbell SM, Yamamoto SS, Yuan Y. The implementation of target trial emulation for causal inference: a scoping review. *J Clin Epidemiol*. 2023;162:29-37. doi:10.1016/j.jclinepi.2023.08.003

5.	Scola G, Chis Ster A, Bean D, Pareek N, Emsley R, Landau S. Implementation of the trial emulation approach in medical research: a scoping review. *BMC Med Res Methodol*. 2023;23(1):186. doi:10.1186/s12874-023-02000-9

6.	Moher D, Schulz KF, Simera I, Altman DG. Guidance for Developers of Health Research Reporting Guidelines. *PLOS Med*. 2010;7(2):e1000217. doi:10.1371/journal.pmed.1000217

7.	Rashidi E. Completeness and Bias Profile of AI-Generated Target Trial Protocols Addressing Novel Drug Safety and Effectiveness Questions. Oral presented at: 42nd International Conference on Pharmacoepidemiology & Therapeutic Risk Management; August 31, 2026; Milan, Italy. doi:https://doi.org/10.1002/pds.70409

8.	Abstracts of ISPEs 2026, 42nd International Conference, August 29–September 2, 2026, Milan. *Pharmacoepidemiol Drug Saf*. 2026;35(S3):e70409. doi:10.1002/pds.70409

9.	Introducing ChatGPT. OpenAI. March 13, 2024. Accessed December 13, 2026. https://openai.com/index/chatgpt/

10.	OSF. Accessed December 13, 2026. https://osf.io/registries/rwe/discover

11.	Home | ClinicalTrials.gov. Accessed December 13, 2026. https://clinicaltrials.gov/

12.	Hansford HJ, Cashin AG, Jones MD, et al. Reporting of Observational Studies Explicitly Aiming to Emulate Randomized Trials: A Systematic Review. *JAMA Netw Open*. 2023;6(9):e2336023. doi:10.1001/jamanetworkopen.2023.36023

13.	Wang SV, Schneeweiss S, RCT-DUPLICATE Initiative. Emulation of Randomized Clinical Trials With Nonrandomized Database Analyses: Results of 32 Clinical Trials. *JAMA*. 2023;329(16):1376-1385. doi:10.1001/jama.2023.4221

14.	Rosenkranz GK. A note on the Hodges-Lehmann estimator. *Pharm Stat*. 2010;9(2):162-167. doi:10.1002/pst.387
